# The Rhythm Evaluation for AntiCoagulaTion with Continuous Monitoring of Atrial Fibrillation (REACT-AF) Trial: Design and Rationale

**DOI:** 10.64898/2026.12.09.26370094

**Authors:** W. Andrew Mould, Lauren Keene, Cailin E Whisler-Brady, Shea N. Smith, Nadia Elkarra, Dylan A Lowe, Alejandro Cabrera, Gayane Yenokyan, Lynne Goodreau, Jeffrey E Olgin, Marco V. Perez, Daniel F. Hanley, Rod Passman

## Abstract

Atrial fibrillation (AF) is the most common sustained arrhythmia in adults and is a major cause of stroke. Continuous oral anticoagulation (OAC) reduces ischemic stroke risk but increases major and minor bleeding events, thus limiting its use. The primary objective of the Rhythm Evaluation for Anticoagulation with Continuous Monitoring of Atrial Fibrillation Trial (REACT-AF (NCT05836987)) is to assess whether time-delimited direct OAC (DOAC) therapy guided by an AF sensing smart watch (AFSW) is non-inferior to continuous DOAC therapy for a composite endpoint of ischemic stroke, systemic embolism, and all-cause mortality. The secondary objective is to assess whether AFSW-guided DOAC reduces major bleeding events. Eligible patients include those with CHA_2_DS_2_-VASC score of 1-5 for men and 2-5 for women who are on DOAC therapy and have less than one hour of AF per month over the prior 3 months. Patients are randomized in a 1:1 fashion to either current standard of care of continuous DOAC therapy or time-delimited DOAC approach using the AFSW to detect an AF event. Under the novel treatment strategy, participants are instructed to resume a 30-day course of DOAC therapy in response to a detected episode of AF by the AFSW. Enrollment began in 2023 with a projected enrollment of 5,350 individuals from up to 100 US sites with a follow-up of 5 years or trial completion.

**Trial registration:** ClinicalTrials.gov <u>NCT05836987</u>

## Introduction

Atrial fibrillation (AF) is the most common sustained heart rhythm disorder affecting an estimated 10.6 million Americans and a lifetime risk of 25-33%.^1,2^ The aging population and rising prevalence of AF-related risk factors, including obesity and diabetes, are contributing to an “epidemic” of AF that is projected to affect nearly 16 million Americans by the year 2050.^3^ Clinical consequences of AF are varied and often serious. AF is associated with congestive heart failure, dementia, premature death, and a 3- to 5-fold higher risk of stroke, the most feared outcome of the arrhythmia. Continuous oral anticoagulation (OAC) reduces stroke risk but exposes the patient to sustained and significant risk of major and minor bleeds. These competing risks have made stroke prevention among the most challenging aspects of AF management and highlight the need for innovative approaches.

Studies of patients with cardiac implantable electronic devices show that stroke risk is temporally related to AF onset and duration,^4^ while bleeding risk continues throughout OAC exposure, even during long AF-free periods when stroke risk is low. The advent of rapid-onset direct OACs (DOACs) paired with AF-sensing validated algorithms that can detect an irregular pulse^5^ on a smartwatch (AFSW) allows for precision-targeted, time-delimited anticoagulation given only in response to a prolonged AF episode. The Rhythm Evaluation for AntiCoagulaTion with Continuous Monitoring for AF (REACT-AF) trial (clinicaltrials.gov NCT05836987) is comparing the efficacy and safety of two treatment strategies for stroke prevention in AF: the current standard of care of continuous DOAC versus a novel strategy of DOAC given for only 30 days in response to an AF episode detected by an AFSW. AFSW-guided, time-delimited DOAC treatment is expected to reduce bleeding events while maintaining stroke protection and has potential to improve major clinical outcomes and quality of life while reducing health care utilization.

## Study Objectives

The primary aim of this study is to assess whether AFSW-guided, time-delimited DOAC therapy is non-inferior to continuous DOAC therapy for a composite endpoint that includes ischemic stroke, systemic embolism, and all-cause mortality. The second objective is to assess whether AFSW-guided, time-delimited DOAC therapy significantly reduces major bleeding events compared to continuous DOAC therapy. Exploratory aims include comparing overall satisfaction with assigned anticoagulation management strategy and health-related resource utilization for participants between the two arms.

## Methods

### Study Design and Population

REACT-AF is a multicenter prospective, randomized, open-label, blinded endpoint (PROBE) investigational clinical trial of men and women aged 22-85 with a documented history of non-permanent AF on DOAC therapy and a moderate risk of stroke. It is designed as a pragmatic study, where follow-up, data collection, outcome ascertainment and intervention are delivered through a mobile app using the Eureka Research Platform.^6,7^ A central call center augments the digital platform for troubleshooting and to ensure compliance with follow-up. The Clinical Coordinating Center (CCC) coordinates operations and protocol implementation across enrolling sites. Sites enroll and obtain records for reported hospitalizations, but do not conduct routine participant follow-up. Inclusion and exclusion criteria are shown in Table 1a and 1b and Study Schema in Figure 1. Patients are randomized with stratification of participants by study site, prior ablation status (yes/no), and CHA2DS2-VASc score (1-2, 3-4, or 5). The study aims to enroll 5350 patients from up to 100 US sites.

**Figure 1:**
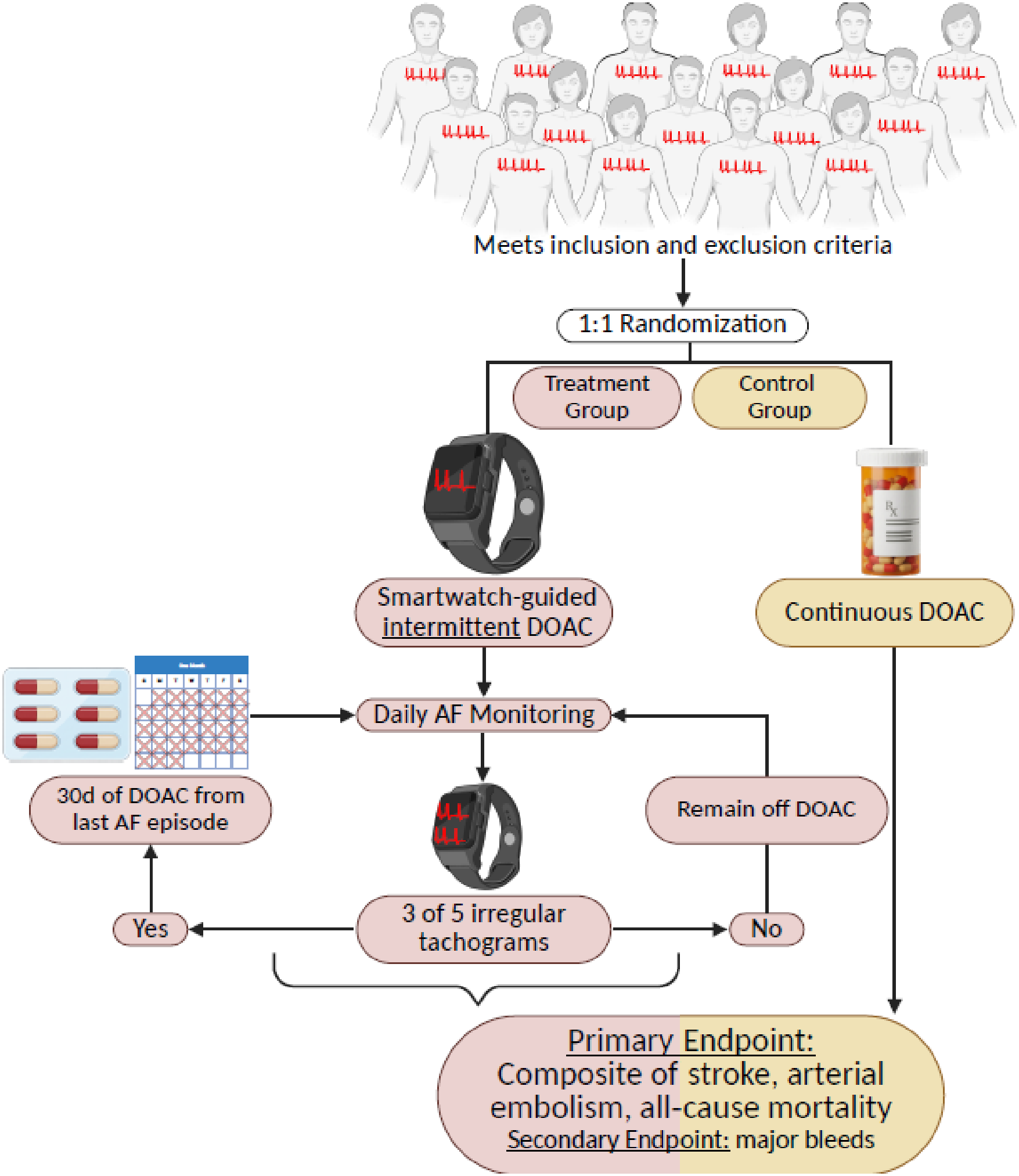
REACT-AF Study Schema

**Table 1a:** Study Inclusion Criteria.

| **Inclusion Criteria:** |
|---|
| 1. 22-85 years of age. |
| 2. English speaking participants |
| 3. History of non-permanent atrial fibrillation. |
| 4. CHA<sub>2</sub>DS<sub>2</sub>-VASC score of 1-5 for men and 2-5 for women without prior stroke or TIA |
| 5. The participant is on a DOAC at the time of screening and willing to stay on DOAC for duration of study. |
| 6. Willing and able to comply with the protocol, including: |
| • Possession of a smartwatch-compatible smartphone (iPhone that supports the latest shipping iOS) with a cellular service plan |
| • Be willing to wear the smartwatch for the suggested minimum of 14 hours a day |
| • Expected to be within cellular service range at least 80% of the time |
| • Be willing to answer PROs |
| 7. Willing and able to discontinue DOAC |
| 8. The participant is willing and able to provide informed consent. |

**Table 1b:** Study Exclusion Criteria.

| **Exclusion Criteria:** |
|---|
| 1. Valvular or permanent atrial fibrillation. |
| 2. Current treatment with warfarin and unwilling or unable to take a DOAC. |
| 3. The participant is a woman who is pregnant or nursing. |
| 4. The participant is being treated with chronic daily oral NSAIDs and is unwilling or unable to discontinue use for the study duration. Use of low-dose aspirin is permitted |
| 5. Existing cardiac rhythm device or indication for a permanent pacemaker, ICD or CRT device or planned insertable cardiac monitor. Insertable cardiac monitors are permitted unless they are being used to guide anticoagulation treatment. |
| 6. Known or suspected symptomatic or asymptomatic atrial fibrillation lasting ≥ 1 hour in each month over the last 3 months. |
| 7. Any documented single AF episode lasting ≥ 1 hour on a cardiac monitor performed within 90 days prior to randomization. |
| 8. Ablation for AF within last month (participants may be consented at the time of ablation and enrolled/ randomized as early as 30 days after an AF ablation). |
| 9. Prior or anticipated left atrial appendage occlusion or ligation. |
| 10. Mechanical prosthetic valve(s) or severe valve disease. |
| 11. Hypertrophic cardiomyopathy. |
| 12. Participant needs DOAC for reasons other than preventing stroke or arterial embolism resulting from AF (i.e., preventing DVT or PE) or needs permanent OAC (i.e., congenital heart defects, prosthetic heart valve). |
| 13. Participants deemed high risk for non-cardioembolic stroke (i.e., significant carotid artery disease defined as stenosis ≥ 75%) based on the investigator's discretion. |
| 14. The participant is enrolled, has participated within the last 30 days, or is planning to participate in a concurrent drug and/or device study during the course of this clinical trial. Co-enrollment in concurrent trials is only allowed with documented pre-approval from the study manager; there is no concern that co-enrollment could confound the results of this trial. |
| 15. The participant has a tattoo, birthmark, or surgical scar over the dorsal wrist area on the ipsilateral side that the AFSW may be worn. |
| 16. The participant has a tremor on their ipsilateral side that the AFSW may be worn. |
| 17. Any concomitant condition that, in the investigator's opinion, would not allow safe participation in the study (e.g., drug addiction, alcohol abuse). |
| 18. Known hypersensitivity or contraindication to direct oral anticoagulants. |
| 19. Documented prior stroke (ischemic or hemorrhagic) or transient ischemic attack. |
| 20. Reversible causes of AF (e.g., cardiac surgery, pulmonary embolism, untreated hyperthyroidism). AF ablation does not constitute reversible AF. |
| 21. > 5% burden of premature atrial or ventricular depolarizations on cardiac monitoring. |
| 22. History of ECG-documented, sustained atrial flutter that has not been treated with ablation (participants with atrial flutter who have been ablated are eligible for enrollment) |
| 23. Stage 4 or 5 chronic kidney disease. |
| 24. Conditions associated with an increased risk of bleeding: |
| • Major surgery in the previous month |
| • Planned surgery or intervention in the next three months that would require cessation of anticoagulation > 2 weeks. |
| • History of intracranial, intraocular, spinal, retroperitoneal, or atraumatic intra-articular bleeding |
| • Gastrointestinal hemorrhage within the past year unless the cause has been permanently eliminated (e.g., by surgery) |
| • Symptomatic or endoscopically documented gastroduodenal ulcer disease in the previous 30 days |
| • Hemorrhagic disorder or bleeding diathesis |
| • Need for anticoagulant treatment for disorders other than AF |
| • Uncontrolled hypertension (SBP >180 mmHg and/or DBP >100 mmHg) |

#### Rationale for Selected Inclusion Criteria

An AF population with a CHA_2_DS_2_-VASc score of 1-5 for men and 2-5 for women was chosen as an entry criterion as these patients constitute the majority of the AF population and are more likely than others to receive a rhythm control strategy, including antiarrhythmic drugs or ablation, compared to those with higher scores. Those with pacemakers or implantable defibrillators with transvenous leads are excluded because the presence of ventricular pacing during AF would prevent R-R irregularities that are the basis of the AF detection algorithm on the AFSW. Patients with prior stroke or TIA are excluded, as guidelines and clinical data strongly favor chronic anticoagulation in these individuals, particularly post-stroke, even in the setting of an apparently effective rhythm control strategy.

### Data Collection

Data collection and delivery of the intervention are done using the Eureka Research Platform.^7,8^ Baseline demographics, medication use, and prior AF treatments are collected at baseline. All follow-up is performed remotely using the individual’s smartphone using the Eureka mobile application. Potential primary and secondary events are collected through a combination of smartphone-based patient reported outcome (ePRO) surveys sent quarterly and in response to a hospitalization event reported by the enrolling site, ePRO, or through voluntary geofencing, along with targeted annual chart review. Geofencing is also a module built within the Eureka app that allows participants to optionally allow the app to access their phone’s GPS for the sole purpose of detecting putative hospitalizations. Geofencing data within Eureka is collected when a participant is present in a healthcare facility for 14 or more consecutive hours. Once a hospitalization is confirmed and reported by the participant, medical records for the event are obtained by the site and transferred to the data coordinating center via the electronic data capture (EDC) system. The call center reaches out to participants (and if necessary, next of kin) when outcome ePROs are not completed. The National Death Index and/or the Social Security Death Index will be reviewed at the conclusion of the study for all participants in whom there was no vital information ascertained. All events are adjudicated by a Clinical Events Committee blinded to the treatment assignment.

### Outcome Definitions

The primary composite endpoint includes ischemic stroke, systemic embolism, and all-cause mortality Stroke is defined as an acute episode of focal or global neurological dysfunction caused by brain, spinal cord, or retinal vascular injury as a result of hemorrhage or infarction. Strokes are classified as: (1) Ischemic stroke, defined as an acute episode of focal cerebral, spinal, or retinal dysfunction caused by infarction of central nervous system tissue. Hemorrhage may be a consequence of ischemic stroke. In this situation, the stroke is an ischemic stroke with hemorrhagic transformation and not a hemorrhagic stroke; (2) Hemorrhagic stroke, defined as an acute episode of focal or global cerebral or spinal dysfunction caused by intraparenchymal, intraventricular, or subarachnoid hemorrhage, or (3) Undetermined stroke, defined as an acute episode of focal or global neurological dysfunction caused by presumed brain, spinal cord, or retinal vascular injury as a result of hemorrhage or infarction but with insufficient information to allow categorization as either ischemic or hemorrhagic. Strokes are categorized by the coordinating center as ischemic, hemorrhagic, or cause unknown based on clinical data, CT or MR scanning, or autopsy. A modified Rankin Score is used to assess the stroke severity at hospital discharge and three to four months later (by phone). A fatal stroke will be defined as death from any cause within 30 days of a stroke.

Systemic embolism is defined as hospitalization for acute vascular occlusion of the extremities or any organ and must be documented by angiography, surgery, scintigraphy, or autopsy and require hospitalization.

The primary cause of all-cause mortality is defined as the underlying disease or injury that initiates the train of events resulting in death. Cardiovascular deaths include deaths that result from acute myocardial infarction, sudden cardiac death, death due to heart failure, death due to stroke, death due to cardiovascular procedures, death due to cardiovascular hemorrhage, and death due to other cardiovascular causes. The proposed categories for classifying a specific cardiovascular cause of death are based on the primary cause rather than the mode of death or an intervening cause.

The secondary endpoint is major bleeding.

Major bleeding is defined as requiring hospitalization and by ≥1 of the following International Society on Thrombosis and Haemostasis (ISTH) criteria: (1) Bleeding associated with a reduction in hemoglobin level of at least 2.0 g/dL; (2) Bleeding leading to transfusion of at least two units of blood or packed cells; or (3) Symptomatic bleeding in a critical area or organ such as intraocular, intracranial, intraspinal or intramuscular with compartment syndrome, retroperitoneal bleeding, intra-articular bleeding, or pericardial bleeding. A major bleed is classified as life-threatening if it meets ≥1 of these criteria: (1) Fatal, symptomatic intracranial bleed; (2) Reduction in hemoglobin level of at least 5.0 g/L; (3) Transfusion of at least 4 U of blood or packed cells; and (4) Associated with hypotension requiring use of intravenous inotropic agents; (5) Necessitated surgical intervention.

### Study Arms

#### Experimental Arm (AFSW Guided DOAC)

All participants randomized to the experimental arm are provided with an AFSW (Apple^TM^, Cupertino CA, Series 8 and above) with a customized Apple Research App that sends tachogram information to Eureka through a custom application program interface (API). The Eureka Research Platform has a custom irregular rhythm notification algorithm that is linked to the smartphone and the secure REACT-AF app within the Eureka cloud for triggering messages/reminders to participants in the intervention arm about when to start and stop their DOAC. A customized study watch face is installed at the time of randomization that refers the participant to the Eureka study phone application to check their DOAC status in real-time (Figure 2). Patients randomized to the experimental arm continue their previously prescribed DOAC for a 30-day run in phase. Throughout the study, the experimental group has daily AF monitoring through their smartwatch with a suggested wear time of a minimum of 14 hours per day. The AFSW uses photoplethysmography (PPG) to opportunistically record in one-minute time intervals the duration between consecutive heartbeats (i.e. tachograms). The recording attempts occur every fifteen minutes when minimal movement is detected (Figure 3). Classification of each tachogram (regular or irregular) is made on the watch (in HealthKit) and transmitted to the Eureka Platform cloud via a special integration used for research. The Eureka Platform computes whether a qualifying AF event has occurred based on the tachogram data received from the AFSW. A minimum of 3 out of 5 consecutive tachograms must be classified as irregular (IDE G230084) over a 24 -hour period to define a qualifying AF event. When a qualifying AF event is detected, participants receive an automatic notification alert from the Eureka app (via push notification and text message) instructing them to initiate their previously prescribed DOAC unless they are experiencing any contradictions to anticoagulation (i.e., recent surgery, recent trauma, or acute bleed) and to complete an ePRO in the Eureka app about starting a DOAC (Figure 4). If a contraindication is reported in the ePRO, the participant is instructed to contact their treating physician. If no contraindications are reported, participants are instructed to initiate their previously prescribed DOAC and receive weekly reminders from the Eureka platform (push notifications and text messages) to take their DOAC. If the participant is already taking a 30-day course of DOAC and experiences a new qualifying AF episode, automated reminders will be extended to 30 days from the most recent qualifying AF. After 30 days of no AF events, participants receive messages from Eureka to stop their DOAC and to complete an ePRO about their compliance. Failure to respond to an AF notification results in a sequence of automated texts, robocalls, and if necessary, communications from the REACT-AF call center. Patients are also contacted if there are periods >72 hours where there are less than 5 tachograms a day, participants are not acknowledging threshold events, or do not complete two consecutive quarterly surveys. Additionally, a coordinator-facing dashboard allows the call center and study monitors to monitor users’ data transmission status to help prevent long periods of dysconnectivity to improve data integrity and participant safety.

**Figure 2:**
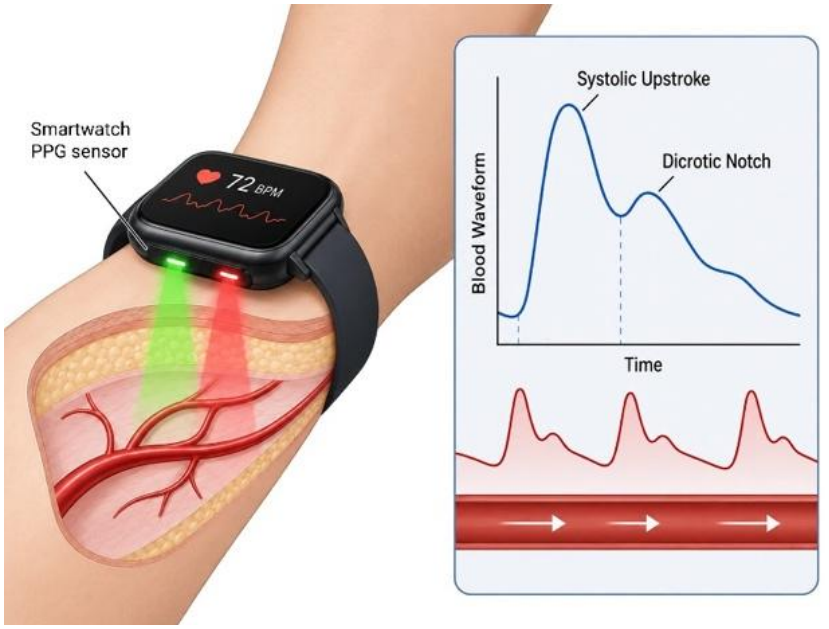
Photoplethysmography (PPG) for tachogram assessment. PPG reflects peripheral pulse wave dynamics. Opportunistic tachogram assessment is performed at 15-minute intervals if minimal movement is detected.

**Figure 3:**
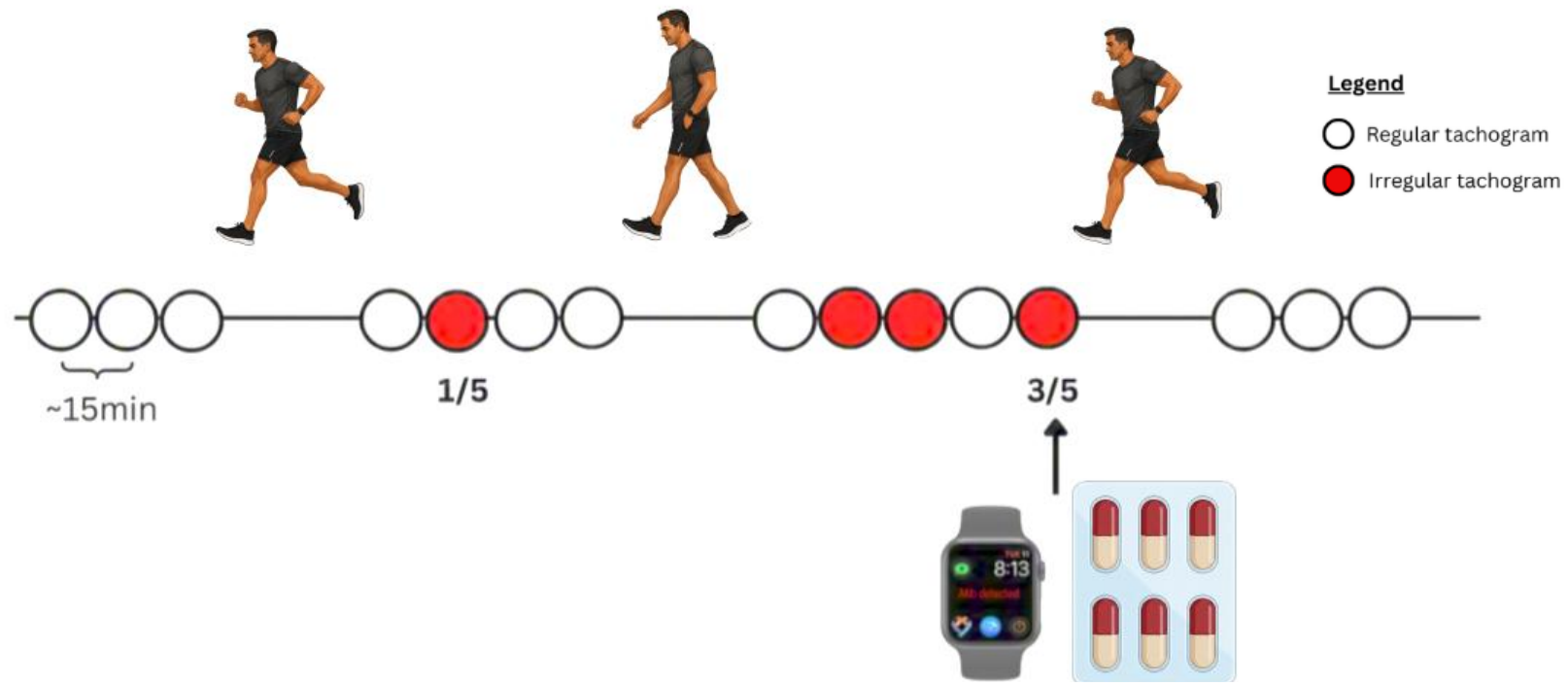
The AFSW takes readings every 15 minutes. During periods of activity tachogram reads are paused but resume upon activity completion. Once 3 out of 5 consecutive tachograms come back irregular, an automatic notification is sent to the participant via Eureka indicating an AF threshold event was detected and to resume taking their DOAC.

**Figure 4:**
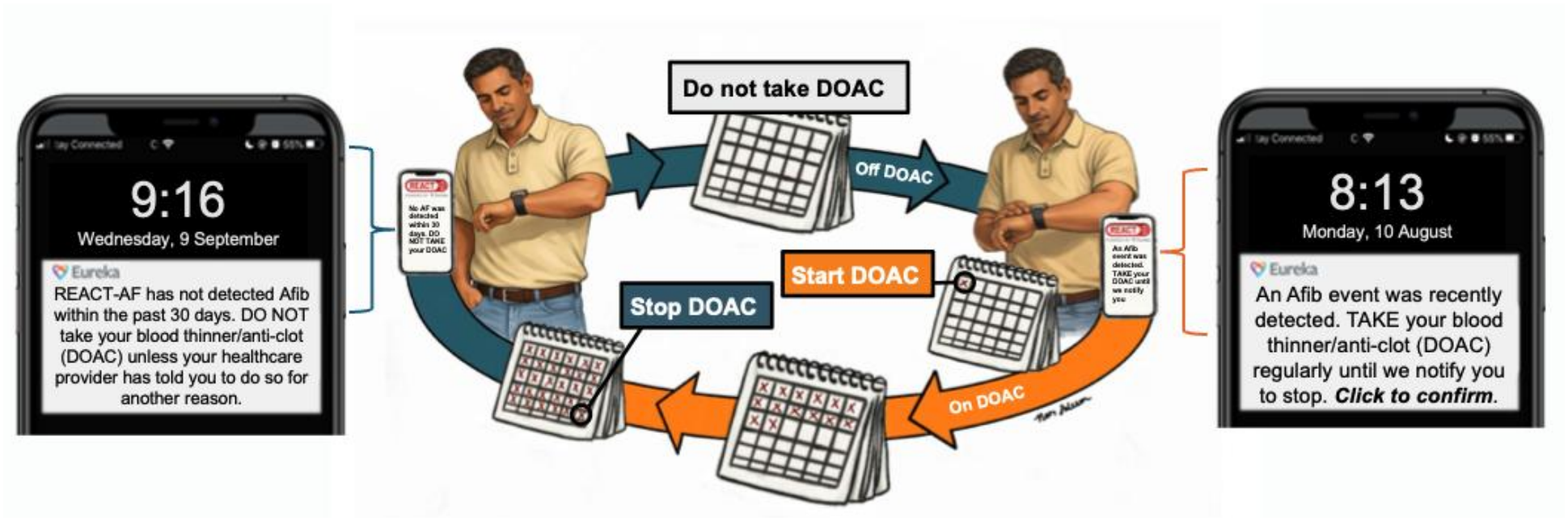
Integrated messaging across AFSW and phone application alert the participant to threshold AF events to initiate DOAC therapy and then again to stop DOAC therapy when no threshold events have occurred within 30 days. Acknowledgement surveys are paired with the start/stop messaging to ensure they are received and acted on.

#### Control Arm (Continuous DOAC therapy)

All participants randomized to the control arm remain on their previously prescribed DOAC regimen as indicated by current practice standards. These participants are expected to take their DOAC through the course of the study as prescribed by their physician unless otherwise contraindicated. Participants in the control arm also use the REACT-AF mobile app within the Eureka platform via their smartphone for study follow-up activities and receive a single text message to take their DOACs regularly as prescribed by their healthcare provider at the time of assignment.

All DOACs approved by the FDA for stroke prevention in non-valvular AF are eligible for use in the study. Dose adjustments in both study arms are made at the discretion of the treating physician, but standard FDA-approved doses based on age, weight, and renal function (according to DOAC) are strongly recommended.

### Primary Statistical Analysis and Sample Size Calculation

The primary aim of the trial is to assess whether AFSW-guided, time-delimited DOAC therapy is non-inferior to continuous DOAC therapy for the composite endpoint of stroke, systemic embolism, and all-cause mortality using a time-to-event approach. The primary null hypothesis to be tested is that the hazard ratio for the intervention arm to the standard of care arm for the composite endpoint is greater than the non-inferiority margin of 1.45 with a one-sided type I error rate of 0.025. Rejection of the null hypothesis implies the AFSW-guided treatment arm is non-inferior to the standard of care of continuous DOAC use. The non-inferiority margin selected of 1.45 is consistent with other major AF trials designed for FDA-approval.

The primary efficacy analysis will be performed on the per-protocol sample that includes randomized participants exposed to their randomized intervention and compliant with their treatment strategy. In this analysis, the participants are censored for three mechanisms: 1) loss to follow-up, withdrawal or drop-out, 2) unidirectional crossover from the experimental to the control arm (for clinical reasons or participant decision) and 3) non-adherence (defined separately for each study arm).

This analytic strategy is selected due to known concerns about the standard intention-to-treat (ITT) approach in non-inferiority trials being anticonservative, leading to a false claim of non-inferiority in the presence of crossover and non-adherence. In addition, the ITT approach estimates the effect of the assigned treatment as opposed to the treatment effectiveness to guide decisions in clinical practice.^9^

The primary statistical Cox proportional hazards model will incorporate inverse probability (IP) weights to account for biases due to attrition and non-adherence and will estimate the hazard ratio of the primary composite endpoint comparing the experimental and control treatments using the compliant patient-time.

With a sample size of 5350 randomized participants and a non-inferiority test at an α = 0.025 (1-sided) significance, the statistical power is 90% to reject the null hypothesis of inferiority in favor of the alternative hypothesis of non-inferiority of the proportion of participants with composite endpoint in the AFSW-guided DOAC arm compared to the continuous DOAC arm. This calculation assumed that the composite endpoint rate in both groups is 2.0% per year over the 60 months follow-up period, a non-inferiority margin of 1.45, 12% loss to follow-up per year, 10% crossover from the AFSW-guided arm to the continuous DOAC arm (who will be considered discontinued from study at the time of crossover), and 1:1 randomization. PASS softwarewas used to compute the power, assuming the log-rank test for non-inferiority.^10^ The calculation was verified using a simulation study with the proposed statistical model and the initial study assumptions. Point estimates for event rates are based on pivotal DOAC trials.^11,12^

#### Sample Size Re-estimation

Sample size re-estimation is planned when the 1000th and 3000th participant reach six months of follow-up. The Data Safety Monitoring Board (DSMB) may request other re-estimates as deemed necessary. Lost-to-follow-up (LTFU), crossover, and observed event rate based on pooled, blinded accumulation of the primary efficacy endpoint events will be calculated and plotted. If LTFU rate, cross-over rate, and event rate are consistent with projected values, no changes will be made to the target study enrollment of 5350 participants. If LTFU rate, crossovers, or event rate are inconsistent with projections, the REACT-AF leadership (under blinded conditions and with documented approval of the NIH, the Steering Committee, and the DSMB) will consider recalculating number of participants needed and other statistical parameters. Because this check and any re-calculation are done under blinded conditions, no meaningful inflation of type I error is expected.

#### Organizational Structure

REACT-AF is a National Heart, Lung, and Blood Institute (NHLBI) Collaborative Clinical Trial with funding awards to the Clinical Coordinating Centers at Northwestern University and to the Data Coordinating Center at Johns Hopkins University. Stanford University leads site management and operational implementation across sites. The University of California, San Francisco, leads digital platform implementation and supports centralized participant follow-up and data collection. (Figure 5).

**Figure 5:**
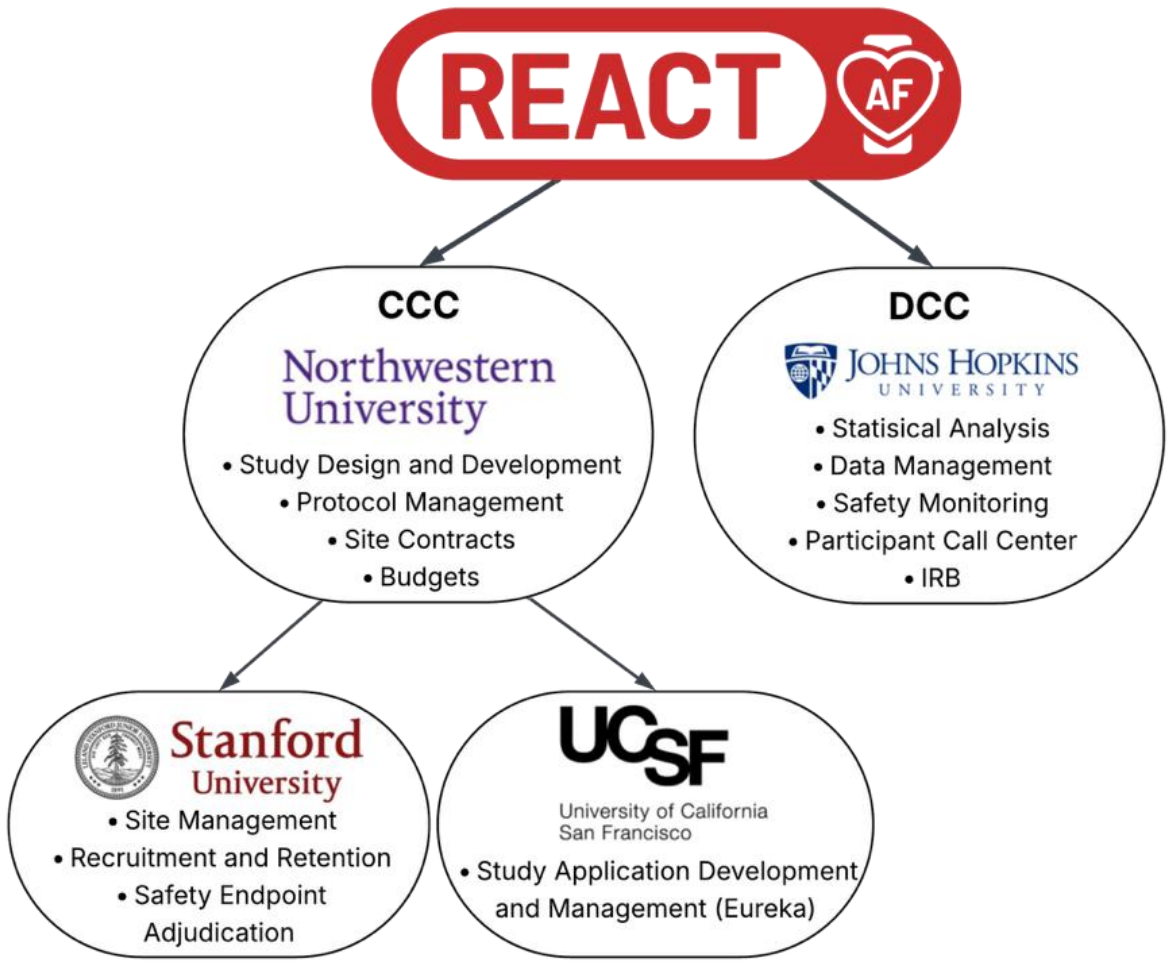
REACT-AF Cluster Award Trial Centers’ Organization

#### Oversight and Monitoring

The Food and Drug Administration (FDA) regulates the Investigational Device Exemption (IDE) for the Eureka study application. The Institutional Review Board (IRB) at Johns Hopkins University School of Medicine oversees the rights and welfare of human participants participating in research as the single IRB of record. The DSMB was selected by NHLBI and organized under NHLBI direction by the Data Coordinating Center at Johns Hopkins; their responsibilities include monitoring participant safety and that there are no unexpected, study-related serious adverse events or medical problems that put participants at higher risk.

## Results

Recruitment for the trial began in July of 2023. As of December 1, 2026, 3,335 of the planned 5,350 participants have been enrolled across 87 sites with rolling follow-up continuing and over 50,000 person months of follow-up collected to date. No analyses of the primary or secondary outcomes have been conducted with an expected completion in late 2029.

## Discussion

REACT-AF is designed to evaluate whether a digital health-guided, time-delimited approach to anticoagulation therapy can provide effective stroke prevention while reducing major bleeds. Success of this trial may lead to personalized rhythm-based strategies for individuals with increased stroke risk and infrequent episodes of AF either spontaneously or as the result of medical interventions including cardioversion, antiarrhythmic drugs, or ablation.

Current guidelines recommend lifelong anticoagulation in patients with AF and at least moderate stroke risk factors regardless of AF burden and irrespective of whether a “successful” rhythm control strategy has been adopted. Given the risks and costs associated with chronic OAC, prior studies have evaluated the safety of discontinuing oral anticoagulation in select rhythm control patients. In the AFFIRM study which evaluated rhythm control with antiarrhythmic drugs, cessation of OAC was associated with increased stroke risk, possibly due to recurrences of clinically silent episodes of AF. 14 More recently, retrospective cohort studies on patients who have undergone AF ablation have demonstrated disparate results regarding stroke risk following OAC discontinuation in those with moderate stroke risk. 15,16 Two randomized controlled trials^13,14^ in post-ablation patients without clinical AF recurrences at least a year following their procedure demonstrated very low stroke risk following discontinuation of OAC, though neither was powered to assess the safety of OAC discontinuation on stroke risk alone. In contrast to these studies which include only post-ablation patients, REACT-AF includes all patients with infrequent or now absent episodes of AF either spontaneously or as the result of lifestyle modification or medical intervention. Given that only a minority of AF patients worldwide are treated with ablation, the results of the present study will be generalizable to a large subset of those with AF. Unlike the current static approach to anticoagulation, our targeted strategy accounts for the dynamic nature of AF where late recurrences, often clinically silent, are not uncommon even with the most aggressive rhythm control strategies. Another stroke prevention option, left atrial appendage occlusion, has been used for those deemed high risk of both stroke and bleeding events while on anticoagulation. Randomized trials comparing stroke and bleeding events in those treated with DOAC or left atrial appendage occlusion showed discordant findings,^14,15^ with neither demonstrating a reduced risk of stroke compared to anticoagulation. Importantly, the use of a consumer-grade digital health device for AF surveillance provides both a critical safety net that allows for reinitiation of OAC in timely manner should an AF episode recur while minimizing the exposure and risk of chronic anticoagulation.

If REACT-AF proves effective, there could be a shift in treatment for low-burden patients who are currently prescribed continuous DOAC therapy. This approach would enable clinicians to reduce the risk of bleeding complications without compromising safety for stroke prevention. With the growing availability of wearable devices, low-risk individuals can monitor their health and engage in a shared decision-making process with their clinicians to provide event associated treatment plans that align with their individual needs without compromising their safety.

## Conclusion

The REACT-AF trial represents a novel, technology-guided application of low-cost, device mediated, precision medicine to a serious and increasingly common problem in patients with AF. The study will focus on the growing population of AF patients with limited vascular risk factors and low-burden AF that still receive life-long anticoagulation by today’s standard of care. By providing efficacious treatments targeted to patients only when they are at the highest risk for cardioembolic events while simultaneously minimizing the exposure to a known risk for bleeding, this study aims to test a new treatment paradigm for this challenging aspect of AF management where efficacy could be maximized while harm minimized.

## Data Availability

Not applicable. Data not generated from trial protocol

## Acknowledgements

The authors would like to thank Noor Saleem for assistance with figure preparation.

## Non-standard Abbreviations and Acronyms

AF: Atrial fibrillation
AFSW: Atrial fibrillation smart watch
DOAC: Direct oral anticoagulation
DSMB: Data Safety Monitoring Board
ePRO: Smartphone-based patient reported outcome
FDA: Food and Drug Administration
IDE: Investigational Device Exemption
IRB: Institutional Review Board
LTFU: Lost-to-follow-up
NHLBI: National Heart, Lung, and Blood Institute
OAC: Continuous oral anticoagulation
PPG: Photoplethysmography
REACT-AF: Rhythm Evaluation for AntiCoagulaTion with Continuous Monitoring for AF

## References

1. Noubiap JJ, Tang JJ, Teraoka JT, Dewland TA, Marcus GM. Minimum National Prevalence of Diagnosed Atrial Fibrillation Inferred From California Acute Care Facilities. J Am Coll Cardiol. 2024;84(16):1501–1508. doi:10.1016/j.jacc.2024.07.014

2. Lloyd-Jones DM, Wang TJ, Leip EP, et al. Lifetime risk for development of atrial fibrillation: the Framingham Heart Study. Circulation. 2004;110(9):1042–1046. doi:10.1161/01.CIR.0000140263.20897.42

3. Miyasaka Y, Barnes ME, Gersh BJ, et al. Secular trends in incidence of atrial fibrillation in Olmsted County, Minnesota, 1980 to 2000, and implications on the projections for future prevalence. Circulation. 2006;114(2):119–125. doi:10.1161/CIRCULATIONAHA.105.595140

4. Turakhia MP, Ziegler PD, Schmitt SK, et al. Atrial Fibrillation Burden and Short-Term Risk of Stroke: Case-Crossover Analysis of Continuously Recorded Heart Rhythm From Cardiac Electronic Implanted Devices. Circ Arrhythm Electrophysiol. 2015;8(5):1040–1047. doi:10.1161/CIRCEP.114.003057

5. Perez M V, Mahaffey KW, Hedlin H, et al. Large-Scale Assessment of a Smartwatch to Identify Atrial Fibrillation. N Engl J Med. 2019;381(20):1909–1917. doi:10.1056/NEJMoa1901183

6. Peyser ND, Marcus GM, Beatty AL, Olgin JE, Pletcher MJ. Digital platforms for clinical trials: The Eureka experience. Contemp Clin Trials. 2022;115:106710. doi:10.1016/j.cct.2022.106710

7. Eureka. Accessed June 29, 2026. https://info.eurekaplatform.org/

8. Turakhia MP, Ziegler PD, Schmitt SK, et al. Atrial Fibrillation Burden and Short-Term Risk of Stroke: Case-Crossover Analysis of Continuously Recorded Heart Rhythm From Cardiac Electronic Implanted Devices. Circ Arrhythm Electrophysiol. 2015;8(5):1040–1047. doi:10.1161/CIRCEP.114.003057

9. Hernán MA, Hernández-Díaz S. Beyond the intention-to-treat in comparative effectiveness research. Clin Trials. 2012;9(1):48–55. doi:10.1177/1740774511420743

10. PASS 2025 Power Analysis and Sample Size Software. NCSS, LLC. 2025. Accessed November 23, 2026. https://www.ncss.com/software/pass/

11. Patel MR, Mahaffey KW, Garg J, et al. Rivaroxaban versus warfarin in nonvalvular atrial fibrillation. N Engl J Med. 2011;365(10):883–891. doi:10.1056/NEJMoa1009638

12. Granger CB, Alexander JH, McMurray JJ V, et al. Apixaban versus warfarin in patients with atrial fibrillation. N Engl J Med. 2011;365(11):981–992. doi:10.1056/NEJMoa1107039

13. Verma A, Birnie DH, Jiang C, et al. Antithrombotic Therapy after Successful Catheter Ablation for Atrial Fibrillation. N Engl J Med. 2026;394(4):323–332. doi:10.1056/NEJMoa2509688

14. Kim D, Shim J, Choi EK, et al. Long-Term Anticoagulation Discontinuation After Catheter Ablation for Atrial Fibrillation: The ALONE-AF Randomized Clinical Trial. JAMA. 2025;334(14):1246–1254. doi:10.1001/jama.2025.14679

15. Landmesser U, Skurk C, Kirchhof P, et al. Left Atrial Appendage Closure or Medical Therapy in Atrial Fibrillation. N Engl J Med. 2026;394(13):1270–1280. doi:10.1056/NEJMoa2513310

